# Mapping the Dawn Phenomenon in Over 6,000 Adults Without Diabetes : A Continuous Glucose Monitoring Study

**DOI:** 10.64898/2026.11.30.26369250

**Authors:** Ori Kitzis, Anastasia Godneva, Eran Segal, Smadar Shilo

## Abstract

**OBJECTIVE:** To characterize the prevalence, magnitude and night-to-night reproducibility of the dawn phenomenon (DP) in adults without diabetes, and its associations with metabolic health.

**RESEARCH DESIGN AND METHODS:** We analyzed 14-day CGM recordings from adults aged 40-70 years without diabetes with concurrent dietary logging in the Human Phenotype Project. The dawn glycemic rise (DR) was defined as pre-breakfast glucose minus the nocturnal nadir; participants averaging ≥20 mg/dL across at least five valid nights were classified DP-positive (DP+). Analyses were age- and sex-adjusted.

**RESULTS:** Of 8,314 participants, 6,196 had at least five valid nights (total 57,641 valid nights). The mean DR across all nights was 13.2 ± 9.9 mg/dL, with a median nadir time of 03:18, and 11.4% of participants were DP+. Within-person night-to-night variability was substantial (mean SD 7.8 mg/dL): 36.4% of participants never reached 20 mg/dL and only 9.1% did so on at least half of their nights. DP+ status and DR magnitude were associated with higher fasting glucose, HbA1c, mean glucose and glycemic variability, whereas adiposity and lipid associations were small Over 2.0 ± 1.2 years, incident prediabetes was more common among DP+ participants (3.7% vs 1.9%; adjusted OR 1.88, 95% CI 1.21-2.92), but not after adjustment for baseline fasting glucose (OR 1.23, 0.75-2.04).

**CONCLUSIONS:** In this cohort of adults without diabetes, dawn phenomenon was present in 11.4%, but was not a stable trait, and its prevalence was highly sensitive to how it was defined. It was not associated with incident prediabetes independently of baseline fasting glucose.

**Article Highlights:** *Why did we undertake this study?:* The dawn phenomenon is common in diabetes and linked to worse outcomes, but it has not been characterized at scale in adults without diabetes.

*What specific question did we want to answer?:* We asked how common and reproducible the dawn rise is in adults without diabetes, and whether it relates to metabolic markers and incident prediabetes.

*What did we find?:* A dawn phenomenon (mean rise ≥20 mg/dL) occurred in 11.4% of 6,196 adults, varied from night to night, and tracked mainly glycemic markers; it did not predict incident prediabetes independently of fasting glucose.

*What are the implications of our findings?:* Standardized multi-night criteria are needed before a CGM-detected dawn rise is interpreted clinically in people without diabetes; its clinical significance remains unclear.

**Twitter summary:** In 6,196 adults without diabetes, a CGM dawn glucose rise of ≥20 mg/dL was seen in 11.4%, but it varied from night to night and did not predict prediabetes beyond fasting glucose.

## Introduction

The dawn phenomenon, first described by Schmidt et al. in 1981, is an early-morning rise in blood glucose that typically occurs between 04:00 and 08:00 in the absence of preceding nocturnal hypoglycemia (1,2). Its pathophysiology is multifactorial, involving circadian regulation by the hypothalamic suprachiasmatic nucleus and nocturnal rises in growth hormone and cortisol that reduce hepatic and peripheral insulin sensitivity and promote hepatic glucose production(3–5). During the early-morning hours, insulin clearance also increases physiologically; in healthy individuals, adequate insulin secretion and sensitivity normally offset these changes so that clinically meaningful hyperglycemia does not develop (6,7), and studies in healthy adolescents suggest that increased insulin clearance, rather than growth-hormone-mediated insulin resistance, is the primary driver in this setting (8).

In both type 1 and type 2 diabetes the dawn phenomenon is common. In the original overnight closed-loop insulin-infusion studies, insulin requirements rose by at least half in about three quarters of patients with either type of diabetes (9), and CGM-based studies using the nadir-to-pre-breakfast increment report it in roughly half of individuals (10–12), with a mean magnitude of approximately 20 mg/dL in type 2 diabetes that does not vary with age (11) and an onset typically around 03:00 in type 1 diabetes (12). Its presence is associated with higher HbA1c, greater glycemic variability and reduced time in range (13). It also exacerbates post-breakfast hyperglycemia even when fasting glucose is comparable (14). Its magnitude carries prognostic weight: severe dawn phenomenon predicts long-term all-cause mortality in type 2 diabetes (15), and oral glucose-lowering agents attenuate but do not abolish it(13,16). In type 1 diabetes, studies based on nocturnal insulin requirements reported the phenomenon to be relatively reproducible across nights (9,17,18). By contrast, studies using the nadir-to-pre-breakfast glucose increment, found large interday fluctuations at the individual level, with a median interday difference of 15.0 mg/dL (IQR 0-21.0) between two consecutive days (13).

By contrast, evidence in people without diabetes is sparse and conflicting: early physiological studies in healthy volunteers were small (6 to 10 participants) and reached opposite conclusions, some describing an early-morning rise in insulin secretion, with or without a measurable increase in glucose (6,7), and others finding no early-morning change at all (19). To the best of our knowledge, only one prior CGM-based study has quantified it, reporting a dawn phenomenon in 9% of participants with normal glucose tolerance versus 52% of those with type 2 diabetes; however, that study included only 360 participants and did not explore the clinical implications of the phenomenon in the normoglycemic range (10).

Continuous glucose monitoring (CGM) measures interstitial glucose every 5-15 minutes and captures the dawn rise (DR) far more precisely than self-monitored blood glucose (20–22). Here we leverage 14-day CGM recordings from thousands of deeply phenotyped adults without diabetes in the Human Phenotype Project (HPP) cohort (23–26) to characterize the prevalence, and the inter- and intra-personal variability of the dawn phenomenon in people without diabetes. Because a measurable dawn rise implies incomplete compensation for the nocturnal counter-regulatory surge, we hypothesized that even in otherwise healthy adults it may signal early, subclinical impairment in glucose regulation; we therefore tested its associations with metabolic markers cross-sectionally and with incident dysglycemia prospectively.

## Research Design and Methods

### Study design and data

This study used cross-sectional and longitudinal data from the HPP (formerly 10K) cohort, a large prospective study of adults aged 40-70 years in Israel with deep clinical and molecular phenotyping and planned 25-year follow-up (23),(25). Participants wore a FreeStyle Libre Pro flash CGM system for two weeks during which they also completed real-time dietary logging. As CGM generates one glucose reading every 15 minutes, a mean of 1,160 ± 138 readings per participant were included in the analytic cohort, 7.19 million readings in total. The first and last 12 hours of each recording were trimmed, because the accuracy of the FreeStyle Libre sensor varies with sensor age and is lowest at the beginning and end of wear (27); and glucose values were required to fall between 40 and 300 mg/dL. Supplementary Fig. S1 shows how these and the subsequent night-level criteria affected the amount of CGM data retained. Participants also underwent blood tests, anthropometry, blood-pressure measurement, dual-energy X-ray absorptiometry (DXA), and liver ultrasound, with follow-up data obtained through repeat visits and uploaded results from electronic health records.

### Study population

Beginning from all participants 40-70 years old with CGM data, we excluded those diagnosed with diabetes at the time of CGM recording, defined as an ICD-11 diagnosis of diabetes mellitus (5A1x), intermediate hyperglycemia (5A40) or an insulin-resistance syndrome (5A44), or use of a glucose-lowering medication (ATC class A10), and then required concurrent dietary logging. After night- and meal-level validation (described below), the analytic set comprised 57,641 valid nights from 8,314 participants, of whom 6,196 contributed at least five valid nights and formed the primary participant-level cohort (Fig. 1A; Supplementary Fig. S1).

**Figure 1.**
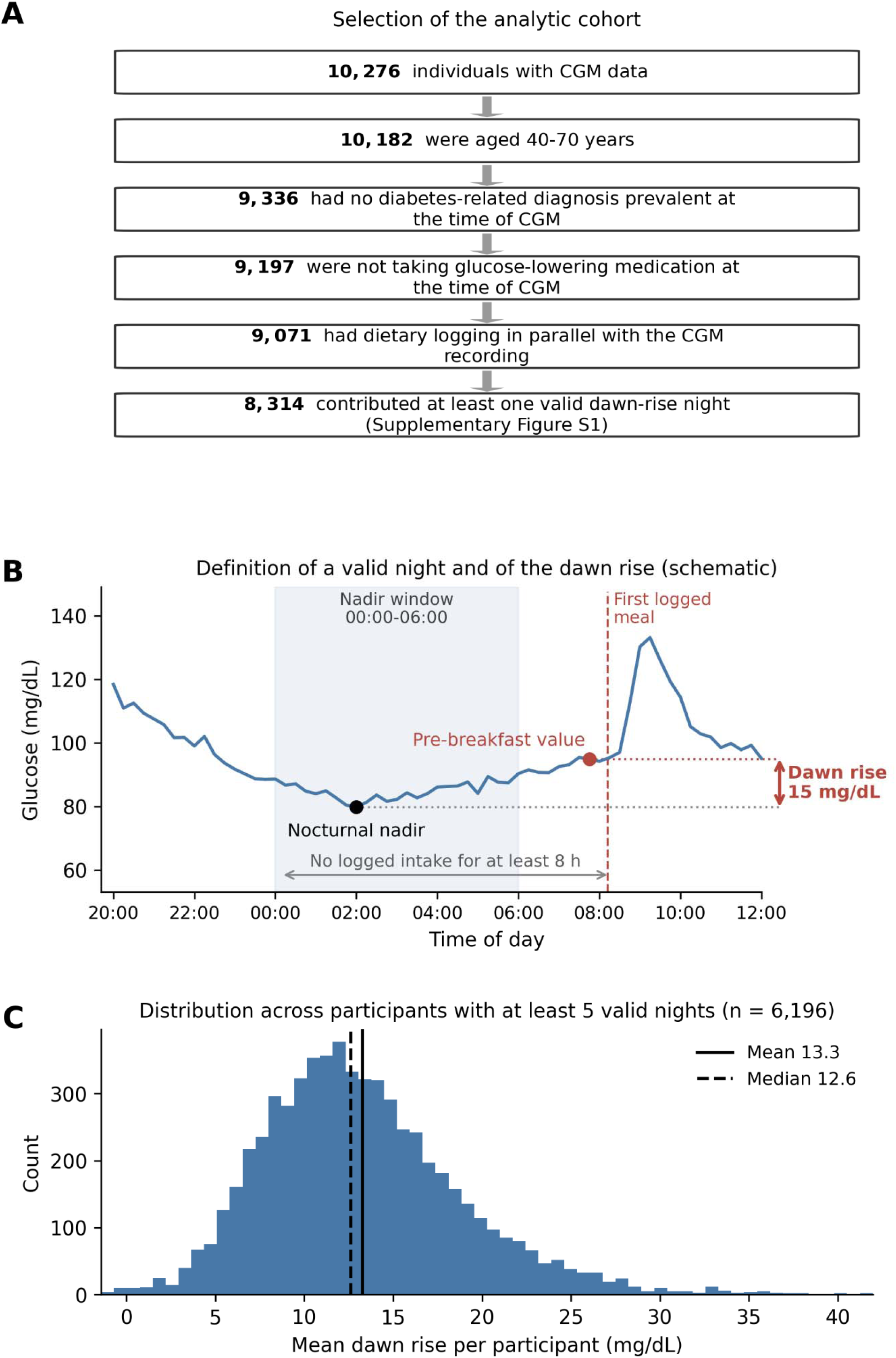
Study cohort, definition of the dawn rise, and its distribution. (A) Sequential selection of the analytic cohort, from all individuals with CGM data to those with dietary logging in parallel with the recording; night-level filtering is shown in Supplementary Fig. S1. (B) A representative valid night. The nocturnal nadir is identified between 00:00 and 06:00 (shaded), the pre-breakfast value is the last reading before the first logged meal (dashed line), and the dawn rise is the difference between them. A night is valid only if the participant logged no intake for at least 8 h before that meal. (C) Distribution of the per-participant mean dawn rise (n = 6,196); the solid line marks the mean and the dashed line the median, and the distribution is right-skewed so the median sits below the mean. The night-level distribution is shown in Supplementary Fig. S3.

### Definition of the dawn rise

The analysis window was defined as the 00:00-10:00 of a calendar day: for each participant the nocturnal nadir was identified between midnight and 06:00, and the pre-breakfast value was taken at the first logged meal (between 06:00 and 10:00). Nights were excluded if they contained a gap of 45 minutes or more in glucose readings (three consecutive missing readings) or if their first reading fell more than 45 minutes after midnight, which would truncate the nadir window (4.2% of otherwise eligible nights). Meal validation required logging of 500-5,000 kcal during the day, at least three logged meal items, and at least 8 hours of fasting before breakfast.

The dawn rise was then defined as the pre-breakfast glucose minus the nocturnal nadir (Fig. 1B), taking as the pre-breakfast (pre-intake) value the last reading at least 20 minutes before the first logged meal, a margin that allows for meals logged only after eating had begun, consistent with the nadir-to-pre-breakfast definition used by Monnier et al. (13). Because meal timing varies in free-living conditions, we anchored the pre-breakfast value to each participant’s own first logged meal rather than to a fixed clock time.

Participants were classified as DP-positive (DP+) when their mean dawn rise was 20 mg/dL or more. This threshold follows Monnier et al., who chose 20 mg/dL because it approximates the 95% confidence interval of total intra- and inter-assay glucose variability applied to a fasting glucose concentration of 126 mg/dL, and because it is close to the mean magnitude of the dawn rise reported in type 2 diabetes (13). A minimum of five valid nights was required for participant-level classification; this cut-off was chosen empirically from a minimum-nights analysis (Fig. 2C), at which the classification reached about 94% agreement with the full-record classification while retaining most participants. Alternative thresholds were examined for robustness (Supplementary Table S1).

**Figure 2.**
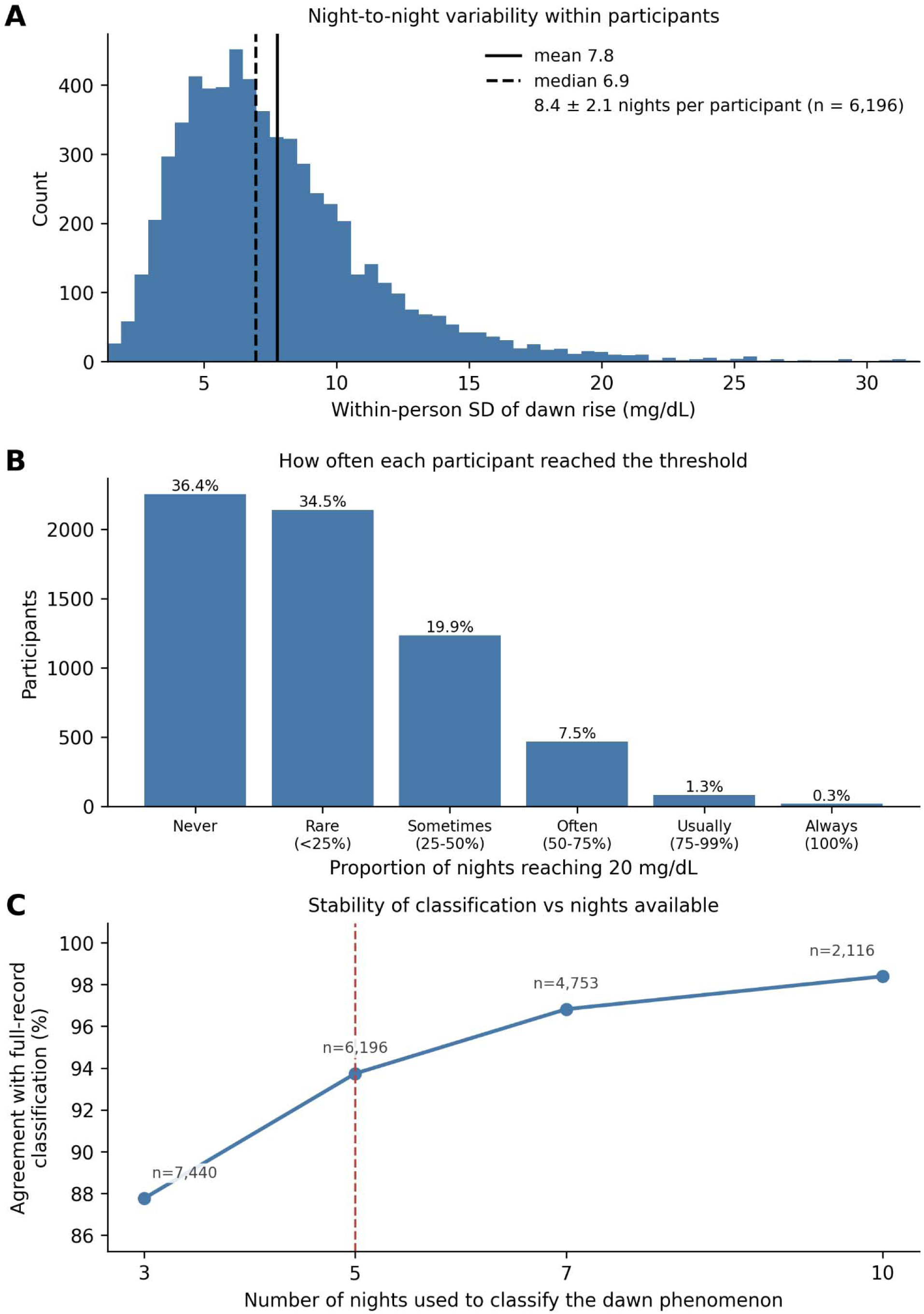
Within-person reproducibility of the dawn rise. (A) Distribution of the within-person (intra-individual) standard deviation of the dawn rise, computed for each participant across all of their valid nights (mean 8.4 ± 2.1 nights per participant, median 8, range 5-12; n = 6,196); the solid line marks the mean and the dashed line the median. (B) Distribution of participants by the proportion of their nights meeting the 20 mg/dL threshold. (C) Agreement between the participant-level classification derived from N nights and that derived from the full record, versus the number of nights used; the dashed line marks the five-night cut-off used in the primary analysis (labels show participants retained). Panels B and C use a per-night classifier, under which a participant counts as DP-positive when at least half of their nights reach the threshold. Participants contributed a mean of 8.4 ± 2.1 valid nights (median 8, range 5-12).

### Variables

The primary measure was the early-morning glucose rise derived from CGM. Age and sex were treated as confounders. Additional variables were selected because they have previously been reported to be associated with glucose metabolism or diabetes risk, and were grouped as follows: (A) Body composition and metabolic markers: body mass index (BMI) and waist circumference; total fat mass, android tissue fat percentage and visceral adipose tissue mass measured by DXA (GE Lunar Prodigy Advance, GE Healthcare, USA; analyzed with the GE CoreScan and OneScan software applications); and blood lipid profile, comprising High-Density Lipoprotein (HDL) and Low-Density Lipoprotein (LDL) cholesterol, triglycerides and the triglyceride-to-HDL ratio. (B) Vascular health: sitting systolic and diastolic blood pressure, from which pulse pressure and mean arterial pressure were derived. (C) Glycemic markers: fasting glucose and HbA1c. (D) Liver health: ultrasound liver attenuation, elasticity, viscosity and sound speed, markers of steatotic liver disease. (E) Dietary intake: median daily caloric intake and the percentage of daily calories derived from carbohydrate, fat and protein, computed from real-time food logging. These are habitual, participant-level measures summarizing all quality logging days of the recording, rather than the intake of the specific day preceding each night. The clock time of the last meal logged on the preceding evening, and the overnight fasting interval until breakfast, were derived from the same logs. (F) CGM-derived glycemic metrics computed over the full two-week recording, including the mean of daily differences (MODD), the mean amplitude of glycemic excursions (MAGE) and the average daily risk range (ADRR). Fasting glucose, HbA1c and lipids came from health maintenance organization blood tests, available at baseline and, for a subset, at follow-up; all other measures were obtained at the baseline visit. Participants are followed through annual questionnaires and biennial research-site visits that repeat the baseline measurements (23,25).

### Statistical analysis

Normal distribution of the data was assessed with the Shapiro-Wilk test, and variables were summarized as mean (SD) when approximately normally distributed and as median (IQR) otherwise. Associations between the dawn rise and continuous variables were assessed with partial correlations adjusted for age and sex (Pearson, or Spearman when the residuals were not normally distributed), and DP+ and DP- groups were compared using Welch t or Mann-Whitney tests with Cohen d and 95% confidence intervals. Incident diagnoses were compared using odds ratios with a Haldane-Anscombe correction and chi-square or Fisher exact tests. The association of the dawn rise with incident prediabetes was further assessed with logistic regression adjusted for age and sex and then additionally for baseline fasting glucose and HbA1c. Reproducibility was assessed through within-person variability, consistency categories, split-half agreement and the minimum-nights analysis. P values were corrected for multiple comparisons using the false discovery rate (FDR). Tests were two-sided, and an FDR-corrected P value below 0.05 was considered significant. Split-half agreement tests whether two independent halves of a record agree, whereas N-night versus full-record agreement tests whether a short record reproduces the complete one. Diet and meal timing were also analyzed at the night level, pairing each night with the preceding day’s intake and with the clock times of the previous evening’s last meal and of breakfast, in age- and sex-adjusted models for repeated nights that separated within- from between-person effects; the between-person contribution of habitual timing was the increase in R² over age and sex. Among the CGM-derived metrics we report the time spent above 140 and above 180 mg/dL rather than the 70-180 mg/dL time-in-range used in diabetes (28), because the 70 mg/dL hypoglycemia threshold has limited relevance in normoglycemic adults, who spend about 96% of the time between 70 and 140 mg/dL (29).

### Ethical approval

The HPP cohort study is conducted in accordance with the Declaration of Helsinki and was approved by the Institutional Review Board of the Weizmann Institute of Science (approval number 2392-4). All participants provided written informed consent on arrival at the research site. All personal identifiers were removed prior to computational analysis to ensure anonymity.

## Results

### Study population

We analyzed the glucose dawn-rise in 57,641 valid nights from 8,314 adults without diabetes, of whom 6,196 contributed at least five valid nights (Supplementary Fig. S1). The cohort was 54.7% female with a mean age of 51.2 ± 7.5 years; baseline characteristics of study participants are shown in Table 1.

**Table 1.** Baseline characteristics of the study population by dawn-phenomenon status. Values are mean (SD) unless noted. The All column pools the two groups for each measure; DP+ denotes a mean dawn rise of at least 20 mg/dL. The number of participants contributing to each measure varies by data availability, so column totals differ between rows.

| **Characteristic** | All (n=6,196) | **DP- (n=5,488)** | **DP+ (n=708)** |
|---|---|---|---|
| Age, years | 51.2 (7.5) | 51.1 (7.5) | 52.1 (7.6) |
| Female sex, n (%) | 3,392 (54.7) | 3,004 (54.7) | 388 (54.8) |
| BMI, kg/m2 | 25.6 (3.9) | 25.6 (3.9) | 25.9 (4.2) |
| Waist circumference, cm | 87.7 (11.5) | 87.6 (11.5) | 88.2 (11.9) |
| Systolic BP, mmHg | 119.3 (16.5) | 119.1 (16.4) | 120.7 (16.9) |
| Diastolic BP, mmHg | 77.3 (10.2) | 77.3 (10.2) | 77.6 (10.6) |
| Fasting glucose, mg/dL | 91.9 (9.0) | 91.4 (8.5) | 95.2 (11.7) |
| HbA1c, % / mmol/mol | 5.36 (0.38) / 35.1 (4.2) | 5.35 (0.38) / 35.0 (4.2) | 5.42 (0.39) / 35.7 (4.3) |
| HDL cholesterol, mg/dL | 55.5 (13.4) | 55.3 (13.4) | 56.6 (13.7) |
| LDL cholesterol, mg/dL | 122.8 (35.6) | 123.2 (36.2) | 119.8 (30.6) |
| Triglycerides, mg/dL | 107.4 (57.5) | 107.3 (57.5) | 108.3 (57.6) |
| Total fat mass, g | 23,696 (7,826) | 23,636 (7,779) | 24,149 (8,160) |
| Android fat, % | 36.4 (10.2) | 36.4 (10.2) | 36.7 (10.4) |
| Total energy, kcal/day | 1,575 (392) | 1,578 (390) | 1,555 (403) |
| Carbohydrate, % kcal | 41.4 (7.8) | 41.5 (7.8) | 40.7 (8.1) |
| Protein, % kcal | 18.6 (4.1) | 18.5 (4.1) | 19.1 (4.5) |
| Fat, % kcal | 39.2 (6.3) | 39.1 (6.3) | 39.5 (6.5) |
| CGM mean glucose, mg/dL | 95.4 (10.6) | 95.0 (10.3) | 98.8 (12.3) |

### Magnitude, timing and prevalence of the dawn rise

At the night level, the mean dawn rise was 13.2 ± 9.9 mg/dL (median 10.8, IQR 7.2-18.0; Supplementary Fig. S3), and at the participant level the mean was 13.3 ± 5.8 mg/dL (median 12.6, IQR 9.4-16.4; Fig. 1C). The nocturnal nadir occurred at a median time of 03:18 (IQR 01:46-04:39). Using the 20 mg/dL threshold, 11.4% of participants (708 of 6,196) were classified as DP+ (mean dawn rise ≥ 20 mg/dL across at least five valid nights). The dawn rise increased modestly with age (Supplementary Fig. S2): each decade was associated with a 0.39 mg/dL increase in mean dawn rise and a 20% higher odds of being DP+ (OR 1.20 per decade, 95% CI 1.08-1.33), with no difference between sexes.

### Within-person reproducibility

Participants contributed a mean of 8.4 ± 2.1 valid nights (median 8, IQR 7-10, range 5-12). The dawn rise was variable from night to night: the within-person standard deviation averaged 7.8 ± 4.0 mg/dL (median 6.9, IQR 5.1-9.5; Fig. 2A). Although 63.6% of participants met the DP threshold on at least one night, only 9.1% did so on at least half of their nights and 36.4% never did (Fig. 2B). With a per-night classifier (DP-positive when at least half of the nights reach 20 mg/dL), the two temporal halves of a record agreed in 81.6% (Cohen kappa 0.21). The agreement between N nights and the full record rose to 93.7% at five nights and 96.8% at seven (Fig. 2C).

### Association with CGM-derived glycemic metrics

DP+ participants had a higher CGM mean glucose (98.8 ± 12.3 vs 95.0 ± 10.3 mg/dL, FDR-corrected p < 0.001) and higher glycemic-variability metrics, including MAGE (41.8 ± 12.5 vs 36.3 ± 9.2 mg/dL), ADRR (12.5 ± 4.8 vs 10.1 ± 4.1) and glucose range (121.2 ± 29.6 vs 106.5 ± 26.1 mg/dL), with more time spent above 140 mg/dL (4.1 ± 7.4 vs 2.1 ± 3.1%, r = +0.165) and above 180 mg/dL (0.5 ± 3.3 vs 0.1 ± 0.4%, r = +0.089; all FDR-corrected p < 0.001). The day-to-day metric MODD compares glucose at the same time on consecutive days and is therefore less dependent on single morning excursions; it nevertheless separated the groups as strongly as any other variability measure (d = +0.63).

### Association with clinical and metabolic parameters

Cross-sectional associations are summarized in Fig. 3A. Apart from the CGM-derived metrics, the strongest association was with fasting glucose (partial r = +0.142; DP+ 95.2 vs DP- 91.4 mg/dL, d = +0.42), followed by a weaker positive association with HbA1c (r = +0.063). Other significant associations were small and, for adiposity and lipids, in the metabolically favorable direction: higher HDL cholesterol (r = +0.075) and lower triglyceride-to-HDL ratio (r = −0.047), android fat percentage (r = −0.061), total fat mass (r = −0.035) and waist circumference (r = - 0.035). BMI, blood pressure, LDL cholesterol, triglycerides, visceral fat mass and liver ultrasound measures were not significantly associated.

**Figure 3.**
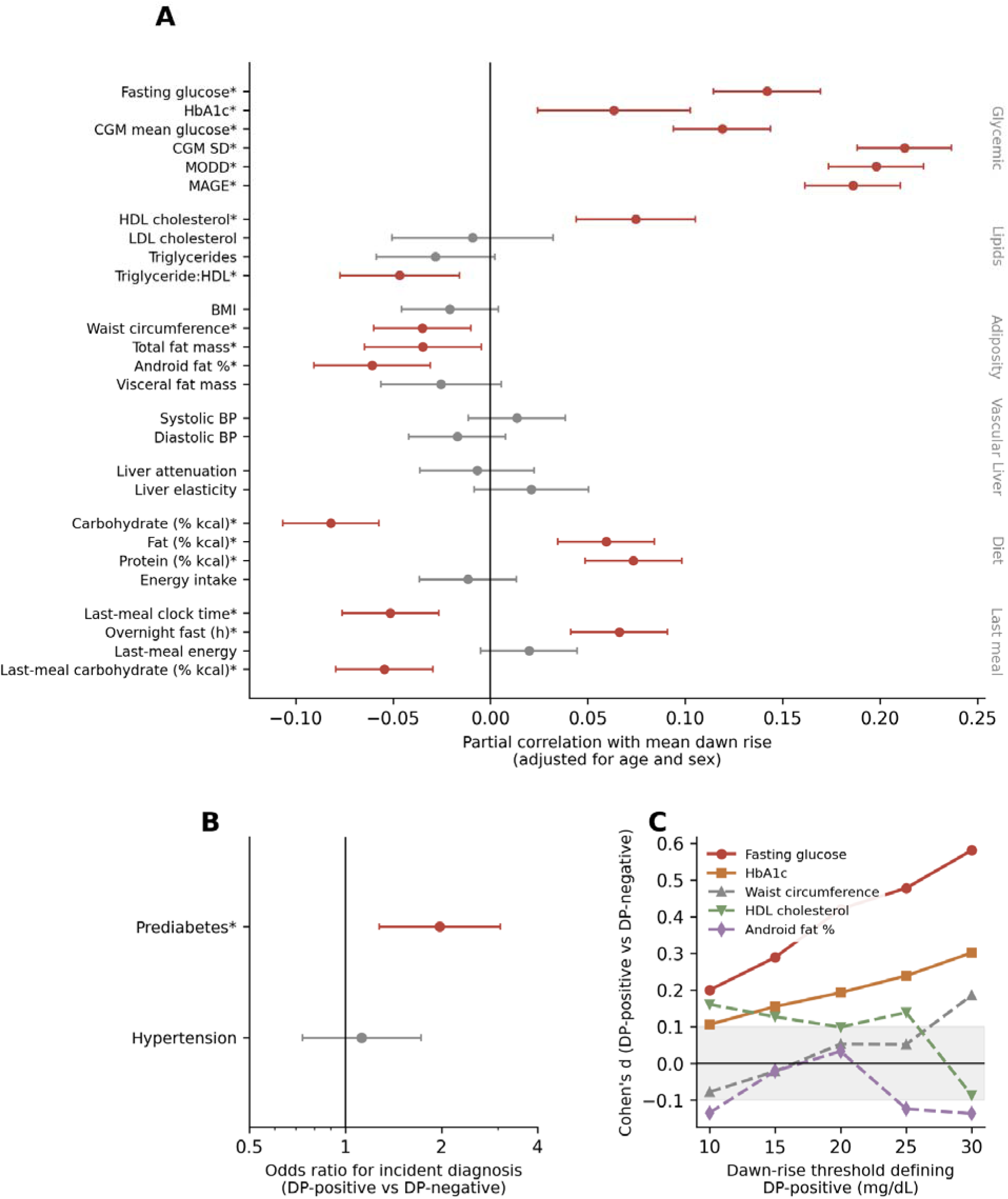
Associations of the dawn rise with clinical parameters and incident outcomes. (A) Age- and sex-adjusted partial correlations (r, 95% CI) between mean dawn rise and clinical parameters, grouped by domain; asterisks mark associations significant after FDR correction. (B) Odds ratios (95% CI) for incident metabolic diagnoses in DP-positive versus DP-negative participants; the asterisk marks the FDR-significant result. Diagnoses with fewer than two incident events (type 2 diabetes, hypoglycemia, obesity) are omitted. (C) Effect size (Cohen d) for DP-positive versus DP-negative participants across increasingly strict dawn-rise thresholds (10, 15, 20, 25 and 30 mg/dL). The glycemic markers (fasting glucose, HbA1c; solid lines) strengthen steadily as the threshold rises, whereas waist circumference, HDL cholesterol and android fat percentage (dashed lines) stay within or close to the shaded near-zero band. The strictest thresholds rest on few DP-positive participants (216 at 25 mg/dL and 71 at 30 mg/dL), so the estimates there are imprecise.

As the dawn rise is measured from the nocturnal nadir, and as expected, a higher nadir was associated with a smaller dawn rise (r = −0.160), we tested whether the inverse adiposity associations reflected the nadir level. Adiposity was positively associated with the nadir (BMI r = +0.138, android fat percentage r = +0.104), and following additional adjustment for the mean nadir, the associations with BMI, waist circumference, total fat mass and visceral fat mass fell close to zero and lost significance (r = −0.002, −0.023, −0.023 and −0.010); android fat percentage weakened (r = −0.061 to −0.048) but remained significant. HDL cholesterol attenuated from r = +0.075 to +0.066 and the triglyceride-to-HDL ratio from −0.047 to −0.027 (no longer significant), both themselves associated with the nadir (r = −0.087 and +0.131).

Dietary factors associated with the dawn rise were examined using the real-time meal logging recorded in parallel with CGM wear (see Methods). At the habitual, participant level, lower habitual carbohydrate (r = −0.082) and higher fat (r = +0.059) and protein (r = +0.073) intake were associated with a larger rise. These associations were not reproduced within individuals: across 57,641 night-day pairs the within-person correlations were negligible (carbohydrate r = - 0.012, fat r = +0.013, protein r = 0.000); only lower energy intake showed a within-person association (r = −0.057) at least as large as its between-person one (r = −0.034). A higher-calorie, more carbohydrate-rich last meal was followed by a higher nocturnal nadir (within-person r = +0.068 for energy, +0.067 for carbohydrate) but an unchanged pre-breakfast glucose value (r = +0.004 and +0.012), and therefore resulted in a slightly smaller glucose rise (r = −0.060 and - 0.053); a longer overnight fast had the opposite effect (nadir r = −0.046, rise r = +0.044). Across 51,926 nights, the last meal was eaten at a median of 20:47 (IQR 19:37-21:55) and varied by about 1.5 h within a participant; eating 1 h later than usual changed the dawn rise by −0.06 mg/dL (95% CI −0.11 to −0.01). Habitual meal timing explained 0.4% of the variance in the mean dawn rise beyond age and sex.

### Dependence of prevalence and clinical associations on the dawn-rise threshold

Because there is no validated CGM-based definition of the dawn phenomenon in adults without diabetes, we examined how the choice of threshold shapes both the prevalence of the phenomenon and its associations with clinical parameters. DP+ prevalence fell steeply as the threshold rose, from 70.5% at 10 mg/dL and 32.9% at 15 mg/dL to 11.4% at 20 mg/dL, 3.5% at 25 mg/dL and 1.1% at 30 mg/dL (Supplementary Table S1a). We also assessed whether restricting to higher-magnitude DP strengthens the associations, using subgroups with a mean dawn rise of at least 25 mg/dL (216 participants, 3.5%) or 30 mg/dL (71 participants, 1.1%).

The glycemic associations strengthened as the threshold rose (Fig. 3C): the effect size for fasting glucose increased from Cohen d = 0.29 at 15 mg/dL to 0.42 at 20 mg/dL and 0.48 at 25 mg/dL, and for HbA1c from 0.15 to 0.24. Adiposity and lipid measures did not differ significantly even at 30 mg/dL; small trends for visceral fat and blood pressure were observed at the strictest thresholds which did not survive FDR correction. Raw split-half agreement rose with the threshold (88% at 25 mg/dL, 95% at 30 mg/dL).

### Association with incident and longitudinal outcomes

Over a mean follow-up of 2.0 ± 1.2 years, incident prediabetes was more common in DP+ than DP- participants (3.7% vs 1.9%; odds ratio 1.97, FDR-corrected p = 0.015; Fig. 3B), while incident hypertension did not differ (OR 1.12). Incident type 2 diabetes was too rare over this follow-up time in our cohort and was therefore not analyzed. Baseline dawn rise was also correlated with follow-up fasting glucose (r = +0.272), although this analysis was based on a small subgroup (n = 195). Because DP+ participants already had higher baseline fasting glucose, we tested whether the dawn rise predicted incident prediabetes independently of baseline glycemia. In age- and sex-adjusted logistic models the association was present (DP+ OR 1.88, 95% CI 1.21-2.92, p = 0.005; per 10 mg/dL of dawn rise OR 1.42, 95% CI 1.10-1.84, p = 0.007).

After adjustment for baseline fasting glucose, neither the DP+ classification nor the continuous dawn rise remained associated with incident prediabetes (OR 1.23, 95% CI 0.75-2.04 and OR 1.12, 95% CI 0.83-1.50, respectively). To rule out that the attenuation was driven by the smaller sample rather than the adjustment itself, we refit the unadjusted model on the same complete-case participants, where the association remained evident (DP+ OR 1.68, 95% CI 1.05-2.70; per 10 mg/dL OR 1.35, 95% CI 1.02-1.78). Models additionally adjusted for HbA1c were uninformative, as the crude association was already non-significant in that smaller subsample (76 events).

## Conclusions

In this large, deeply phenotyped cohort, we provide, to the best of our knowledge, the first population-scale characterization of the dawn phenomenon in adults without diabetes. A measurable dawn rise was present in 11.4% of individuals by the conventional 20 mg/dL threshold, but it varied substantially from night to night, so that reliable classification required several nights of data. This prevalence is in line with the 9% previously reported in individuals with normal glucose tolerance (10), and the median nadir time of 03:18 is consistent with the 03:41 nadir reported by Monnier et al. in type 2 diabetes (30) and with the typical 03:00 onset of the dawn phenomenon in type 1 diabetes (12). The within-person night-to-night SD of 7.8 mg/dL was of a similar order to the within-person day-to-day variability of fasting glucose we previously reported in this cohort (31). Our findings underscore how sensitive the measured prevalence is to the definition used. Moving the 20 mg/dL threshold by 5 mg/dL in either direction changes the prevalence roughly three-fold: 32.9% at 15 mg/dL and 3.5% at 25 mg/dL, and 70.5% at 10 mg/dL against 1.1% at 30 mg/dL (Supplementary Table S1a). The magnitudes at which the dawn phenomenon carries prognostic weight in diabetes are far larger: in inpatients with type 2 diabetes, Cai et al., using the same nadir-to-pre-breakfast increment and strata of roughly 20 mg/dL or less, 20-60, 60-100 and above 100 mg/dL, found excess all-cause mortality only in the highest stratum(15), whereas nearly 90% of our participants had a mean rise below 20 mg/dL. The number of nights sampled matters as well, though less sharply: classification from five nights agreed with the classification from a participant’s full record in 93.7% of cases and from seven nights in 96.8%.

Another central finding is that, in people without diabetes, the dawn rise mainly tracks additional glycemic markers and was associated with fasting glucose, HbA1c and CGM measures of mean glucose and variability. Because the dawn rise is itself defined as a morning glucose excursion, part of its correlation with whole-record variability is expected, although the day-to-day metric MODD, which depends least on that single excursion, separated DP-positive from DP-negative participants just as strongly (d = +0.63). Its associations with adiposity and lipids were small and in the metabolically favorable direction. The adiposity associations were largely, and the lipid associations partly, explained by the level from which the rise is measured: participants with more adiposity had a higher nocturnal nadir, leaving less room for glucose to rise by morning even though their pre-breakfast value was no lower. Blood pressure and liver measures were not associated with the dawn rise.

Habitual diet showed only very weak associations with the dawn rise, which were not reproduced within persons from night to night. A larger, more carbohydrate-rich last meal of the day was followed by a higher nocturnal nadir, consistent with prior evidence that a late evening meal raises nocturnal glucose in healthy adults (32). but with unchanged pre-breakfast value. As the dawn rise is measured upward from the nadir, this reduced the measured rise rather than increasing it. Last meal timing explained less than 1% of between-person variation in DR. The higher incidence of prediabetes among DP+ participants was explained by their higher baseline fasting glucose, so an independent prospective contribution cannot be claimed. In type 2 diabetes, a larger dawn phenomenon was shown to be associated with worse glycemic control and prognosis (13–15). However, these associations have not been shown to be independent of fasting glucose, and in patients matched on fasting glucose, HbA1c and time in range no longer differed (14).

The strengths of this study include its scale, the number of valid nights per participant, the breadth of concurrent phenotyping and the availability of prospective follow-up. A limitation of this study is that we did not measure insulin resistance directly, whether by the gold-standard hyperinsulinemic-euglycemic clamp (33) or by surrogates such as the homeostatic model assessment of insulin resistance (HOMA-IR (34)), so we could not investigate its relationship with the dawn rise.

Additional limitations include the observational design, from which we can describe associations but cannot determine causality; dependence on the completeness and accuracy of participant meal logging, which was addressed by the meal-logging inclusion criteria (see Methods); the known reduction in CGM accuracy at glucose extremes (35,36), likely minor in this largely normoglycemic cohort; and the short follow-up with few incident events and no mortality endpoint, limiting the prospective analyses to preliminary findings; Generalizability is limited by the age range (40-70 years), the use of a single CGM device and the single source population, although the HPP cohort does capture substantial ethnic diversity(25).

In conclusion, our results show that in adults without diabetes, the dawn glucose rise is usually modest. The apparent prevalence of the dawn phenomenon depends heavily on the chosen definition, and its association with incident prediabetes was explained by baseline fasting glucose rather than by the dawn rise itself. As CGM use expands in people without diabetes (29,37), these findings argue for standardized, multi-night criteria before the dawn rise is interpreted clinically, and caution against treating it as an independent risk marker.

## Supporting information

All Supplemental material

## Data Availability

All data produced in the present work are contained in the manuscript. Github link available in the manuscript for analysis code.

https://github.com/oriKitz/dawn-phenomenon-analysis

## Acknowledgments

Dr. Smadar Shilo is the guarantor of this work and, as such, had full access to all the data in the study and takes responsibility for the integrity of the data and the accuracy of the data analysis.

## Article Information

### Author Contributions

O.K. designed and conducted the analyses, interpreted the results and wrote the manuscript. A.G. **conducted analyses**. E.S provided data and interpreted the results. S.S conceived the project, designed the analyses, interpreted the results, wrote the manuscript and supervised the project and analyses.

### Artificial Intelligence

During the preparation of this work the authors used Anthropic Claude in order to edit language and check internal consistency. After using these tools, the authors reviewed and edited the content as needed and take full responsibility for the content of the publication.

### Data and Code Availability

Reference CGM data are available at https://github.com/ayya-keshet/CGMap. The CGMap reference dataset is described in (26). Individual-level Human Phenotype Project diet-log, CGM, wearable step-count and deep-phenotyping data are not publicly distributed because of participant privacy and ethical restrictions set by the study IRB. Bona fide researchers from universities and other research institutions can request access to HPP data through the Human Phenotype Project data access portal at https://humanphenotypeproject.org/data-access or by contacting. Approved access is provided for non-commercial research in a secure cloud-based environment after execution of the required data-use agreement.

Analysis code and privacy-reviewed aggregate outputs needed to reproduce the manuscript figures and tables are maintained at https://github.com/oriKitz/dawn-phenomenon-analysis.

## Bibliography

1. Schmidt MI, Hadji-Georgopoulos A, Rendell M, Margolis S, Kowarski A. The dawn phenomenon, an early morning glucose rise: implications for diabetic intraday blood glucose variation. Diabetes Care. 1981;4(6):579–85.

2. Carroll MF, Schade DS. The dawn phenomenon revisited: implications for diabetes therapy. Endocr Pract. 2005;11(1):55–64.

3. Peng F, Li X, Xiao F, Zhao R, Sun Z. Circadian clock, diurnal glucose metabolic rhythm, and dawn phenomenon. Trends Neurosci. 2022 Jun;45(6):471–82.

4. Campbell PJ, Bolli GB, Cryer PE, Gerich JE. Pathogenesis of the dawn phenomenon in patients with insulin-dependent diabetes mellitus. Accelerated glucose production and impaired glucose utilization due to nocturnal surges in growth hormone secretion. N Engl J Med. 1985 Jun 6;312(23):1473–9.

5. Radziuk J, Pye S. Diurnal rhythm in endogenous glucose production is a major contributor to fasting hyperglycaemia in type 2 diabetes. Suprachiasmatic deficit or limit cycle behaviour? Diabetologia. 2006 Jul;49(7):1619–28.

6. Bolli GB, De Feo P, De Cosmo S, Perriello G, Ventura MM, Calcinaro F, et al. Demonstration of a dawn phenomenon in normal human volunteers. Diabetes. 1984 Dec;33(12):1150–3.

7. Schmidt MI, Lin QX, Gwynne JT, Jacobs S. Fasting early morning rise in peripheral insulin: evidence of the dawn phenomenon in nondiabetes. Diabetes Care. 1984;7(1):32–5.

8. Arslanian S, Ohki Y, Becker DJ, Drash AL. The dawn phenomenon: comparison between normal and insulin-dependent diabetic adolescents. Pediatr Res. 1992 Mar;31(3):203–6.

9. Bolli GB, Gerich JE. The “dawn phenomenon”--a common occurrence in both non-insulin-dependent and insulin-dependent diabetes mellitus. N Engl J Med. 1984 Mar 22;310(12):746–50.

10. Li C, Ma X, Yin J, Mo Y, Zhang L, Lu J, et al. The dawn phenomenon across the glycemic continuum: Implications for defining dysglycemia. Diabetes Res Clin Pract. 2020 Aug;166:108308.

11. Monnier L, Colette C, Sardinoux M, Baptista G, Regnier-Zerbib A, Owens D. Frequency and severity of the dawn phenomenon in type 2 diabetes: relationship to age. Diabetes Care. 2012 Dec;35(12):2597–9.

12. Ostrovski I, Lovblom LE, Scarr D, Weisman A, Cardinez N, Orszag A, et al. Analysis of prevalence, magnitude and timing of the dawn phenomenon in adults and adolescents with type 1 diabetes: descriptive analysis of 2 insulin pump trials. Can J Diabetes. 2020 Apr;44(3):229–35.

13. Monnier L, Colette C, Dejager S, Owens D. Magnitude of the dawn phenomenon and its impact on the overall glucose exposure in type 2 diabetes: is this of concern? Diabetes Care. 2013 Dec;36(12):4057–62.

14. Tan W, Zhang J, Jiang C, Huang Y, Tao X. The Dawn Phenomenon Exacerbates Post- Breakfast Hyperglycemia in Type 2 Diabetes Mellitus: A Cross-Sectional Continuous Glucose Monitoring Study. Br J Hosp Med (Lond). 2026 Mar 11;87(3):51727.

15. Cai J, Peng P, Lu J, Shen Y, Wang C, Mo Y, et al. Severe dawn phenomenon predicts long-term risk of all-cause mortality in patients with type 2 diabetes. Diabetes Metab Res Rev. 2024 May;40(4):e3813.

16. Wang J-S, Lee I-T, Lee W-J, Lin S-D, Su S-L, Tu S-T, et al. The dawn phenomenon in type 2 diabetes: its association with glucose excursions and changes after oral glucose-lowering drugs. Ther Adv Chronic Dis. 2021 Aug 10;12:20406223211033670.

17. Porcellati F, Lucidi P, Bolli GB, Fanelli CG. Thirty years of research on the dawn phenomenon: lessons to optimize blood glucose control in diabetes. Diabetes Care. 2013 Dec;36(12):3860–2.

18. Perriello G, De Feo P, Torlone E, Fanelli C, Santeusanio F, Brunetti P, et al. The dawn phenomenon in type 1 (insulin-dependent) diabetes mellitus: magnitude, frequency, variability, and dependency on glucose counterregulation and insulin sensitivity. Diabetologia. 1991 Jan;34(1):21–8.

19. Simon C, Brandenberger G, Follenius M. Absence of the dawn phenomenon in normal subjects. J Clin Endocrinol Metab. 1988 Jul;67(1):203–5.

20. Rodbard D. Continuous glucose monitoring: A review of successes, challenges, and opportunities. Diabetes Technol Ther. 2016 Feb;18 Suppl 2(Suppl 2):S3–13.

21. Sacks DB, Arnold M, Bakris GL, Bruns DE, Horvath AR, Lernmark Å, et al. Guidelines and recommendations for laboratory analysis in the diagnosis and management of diabetes mellitus. Diabetes Care. 2023 Oct 1;46(10):e151–99.

22. Sugimoto H, Sapir G, Keshet A, Kuroda S. Use of continuous glucose monitoring to stratify individuals without diabetes. Commun Med (London). 2026 Mar 14;6(1).

23. Shilo S, Bar N, Keshet A, Talmor-Barkan Y, Rossman H, Godneva A, et al. 10 K: a large-scale prospective longitudinal study in Israel. Eur J Epidemiol. 2021 Nov;36(11):1187–94.

24. Godneva A, Phillip M, Segal E, Shilo S. Investigating the spectrum of normoglycemia: time in glycemic ranges and their association with metabolic outcomes in individuals without diabetes. Diabetes Care. 2026 Apr 1;49(4):682–90.

25. Reicher L, Shilo S, Godneva A, Lutsker G, Zahavi L, Shoer S, et al. Deep phenotyping of health-disease continuum in the Human Phenotype Project. Nat Med. 2025 Sep;31(9):3191–203.

26. Keshet A, Shilo S, Godneva A, Talmor-Barkan Y, Aviv Y, Segal E, et al. CGMap: Characterizing continuous glucose monitor data in thousands of non-diabetic individuals. Cell Metab. 2023 May 2;35(5):758–769.e3.

27. Tsoukas M, Rutkowski J, El-Fathi A, Yale J-F, Bernier-Twardy S, Bossy A, et al. Accuracy of FreeStyle Libre in Adults with Type 1 Diabetes: The Effect of Sensor Age. Diabetes Technol Ther. 2020 Jan 23;22(3):203–7.

28. Battelino T, Danne T, Bergenstal RM, Amiel SA, Beck R, Biester T, et al. Clinical targets for continuous glucose monitoring data interpretation: recommendations from the international consensus on time in range. Diabetes Care. 2019 Aug;42(8):1593–603.

29. Shah VN, DuBose SN, Li Z, Beck RW, Peters AL, Weinstock RS, et al. Continuous glucose monitoring profiles in healthy nondiabetic participants: A multicenter prospective study. J Clin Endocrinol Metab. 2019 Oct 1;104(10):4356–64.

30. Monnier L, Colette C, Dejager S, Owens D. The dawn phenomenon in type 2 diabetes: how to assess it in clinical practice? Diabetes Metab. 2015 Apr;41(2):132–7.

31. Shilo S, Keshet A, Rossman H, Godneva A, Talmor-Barkan Y, Aviv Y, et al. Continuous glucose monitoring and intrapersonal variability in fasting glucose. Nat Med. 2024 May;30(5):1424–31.

32. Gu C, Brereton N, Schweitzer A, Cotter M, Duan D, Børsheim E, et al. Metabolic Effects of Late Dinner in Healthy Volunteers-A Randomized Crossover Clinical Trial. J Clin Endocrinol Metab. 2020 Aug 1;105(8):2789–802.

33. DeFronzo RA, Tobin JD, Andres R. Glucose clamp technique: a method for quantifying insulin secretion and resistance. Am J Physiol. 1979 Sep;237(3):E214–23.

34. Matthews DR, Hosker JP, Rudenski AS, Naylor BA, Treacher DF, Turner RC. Homeostasis model assessment: insulin resistance and beta-cell function from fasting plasma glucose and insulin concentrations in man. Diabetologia. 1985 Jul;28(7):412–9.

35. Shen L, Xu L, Zhang C, Gong W-W, Jing X-T, Cao M-J, et al. Breaking through diabetes management barriers: Assessing the accuracy of Freestyle Libre Pro flash continuous glucose monitoring in diabetes patients with myocardial infarction. Digit Health. 2024 Oct 3;10:20552076241287840.

36. Mensah IK, Azimi V, Farnsworth CW. Continuous glucose monitors have acceptable accuracy but high discordance at high and low glucose concentrations in pediatric hospitalized patients. Clin Chem. 2025 Sep 3;71(9):962–9.

37. Rákóczi G, Nagy J, Jozaee S, Jozaee S, Szentes BL, Lee J, et al. Differences in Continuous Glucose Monitoring Metrics Between Prediabetes and Normoglycemia: A Systematic Review and Meta-Analysis. J Diabetes Sci Technol. 2026 Mar 3;19322968261426384.

