## Supplementary material for "Mapping the Dawn Phenomenon in Over 6,000 Adults Without Diabetes : A Continuous Glucose Monitoring Study": All Supplemental material

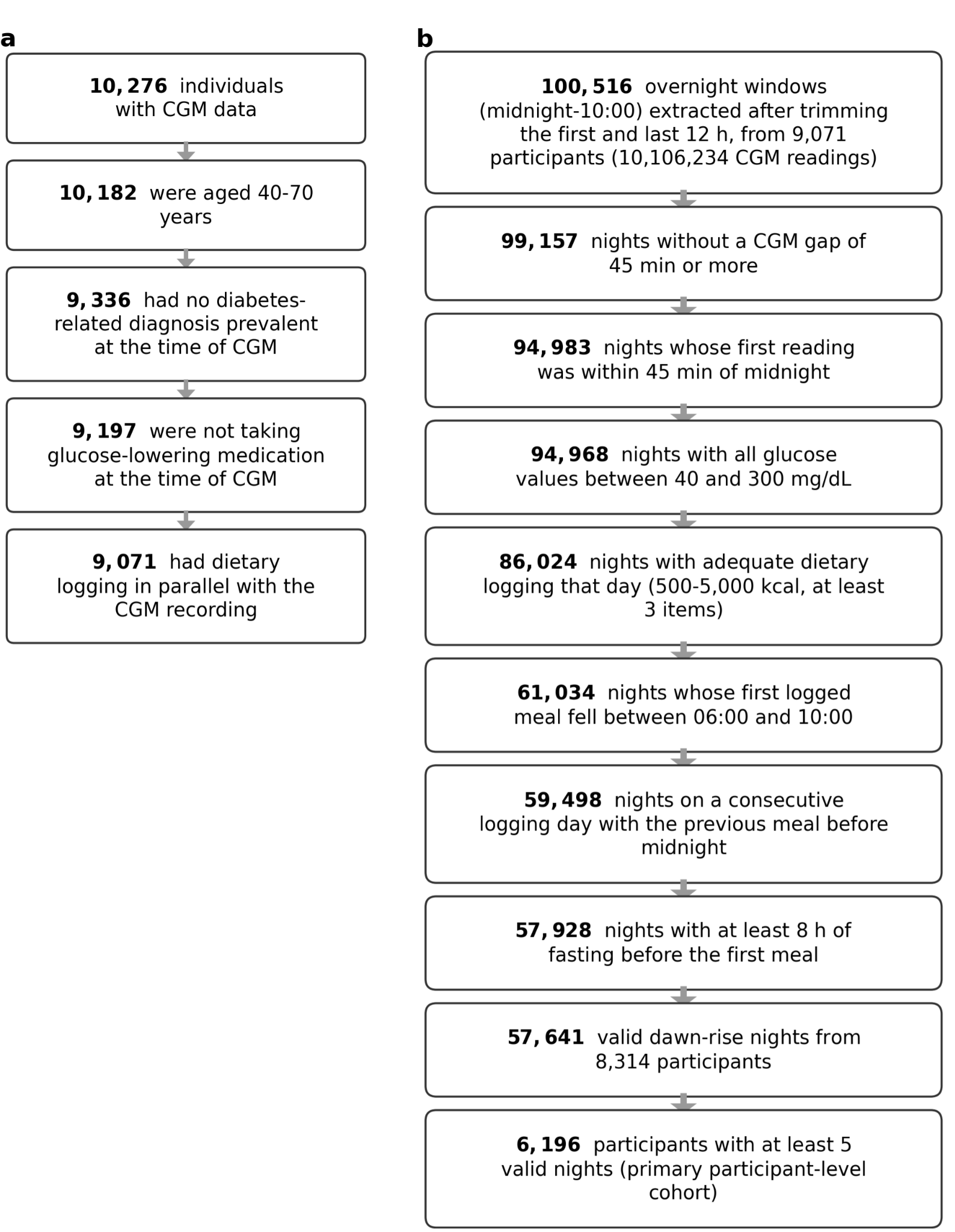

Supplementary Figure S1. Exclusion process for participants and for CGM night-level data. Night-level filtering of the CGM data within the resulting cohort, from all extracted overnight windows to the valid dawn-rise nights and the primary participant-level cohort (at least five valid nights). The number in each box is the count remaining after the criterion in that box has been applied.

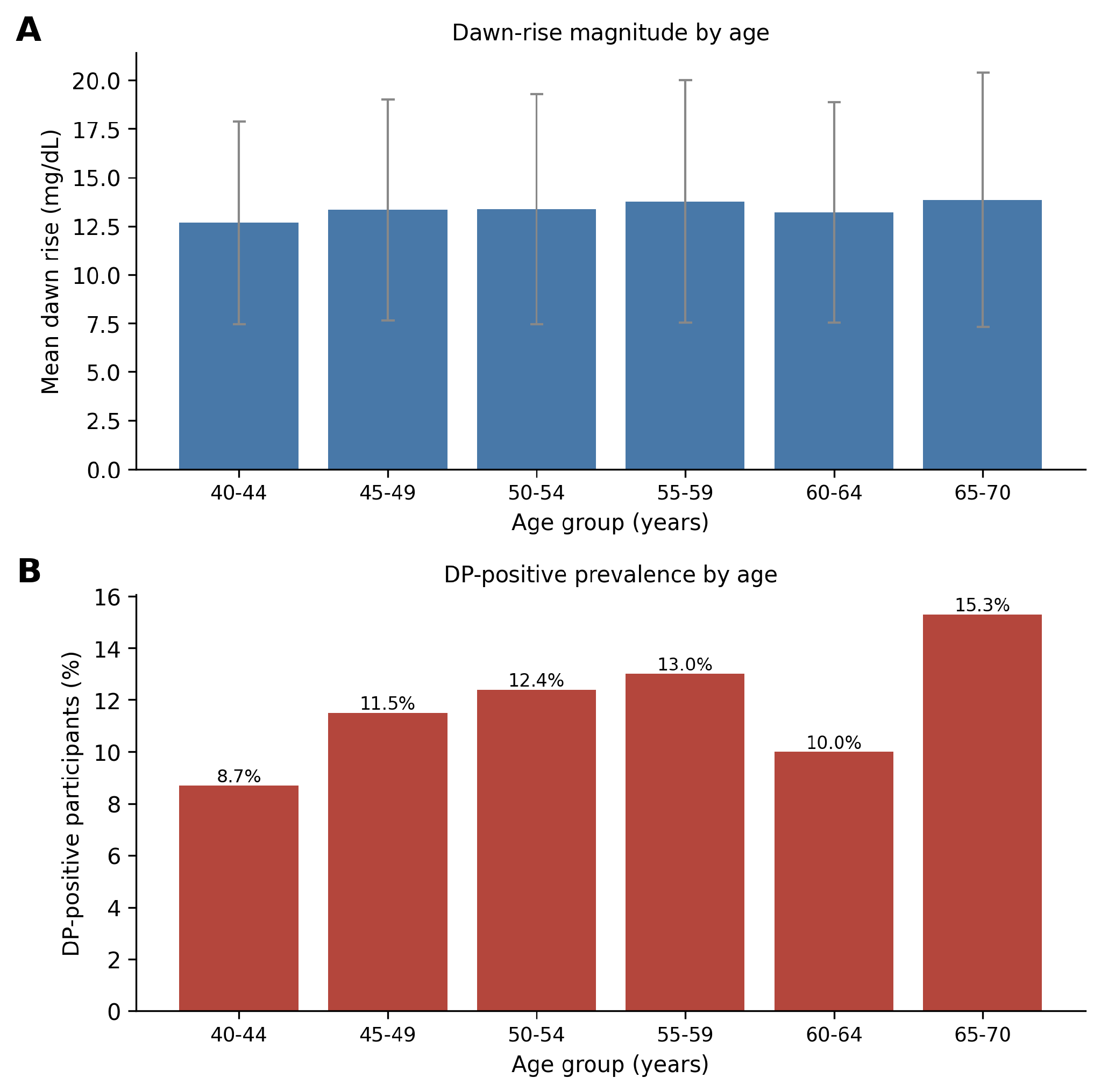

Supplementary Figure S2. Dawn rise by age group. (A) Mean dawn rise (bars, ± SD) by 5-year age group. (B) Prevalence of DP-positive classification (mean dawn rise at least 20 mg/dL) by 5-year age group, with the percentage shown above each bar. Each decade of age was associated with a 0.39 mg/dL higher mean dawn rise and about a 20% higher odds of being DP-positive (r = +0.051).

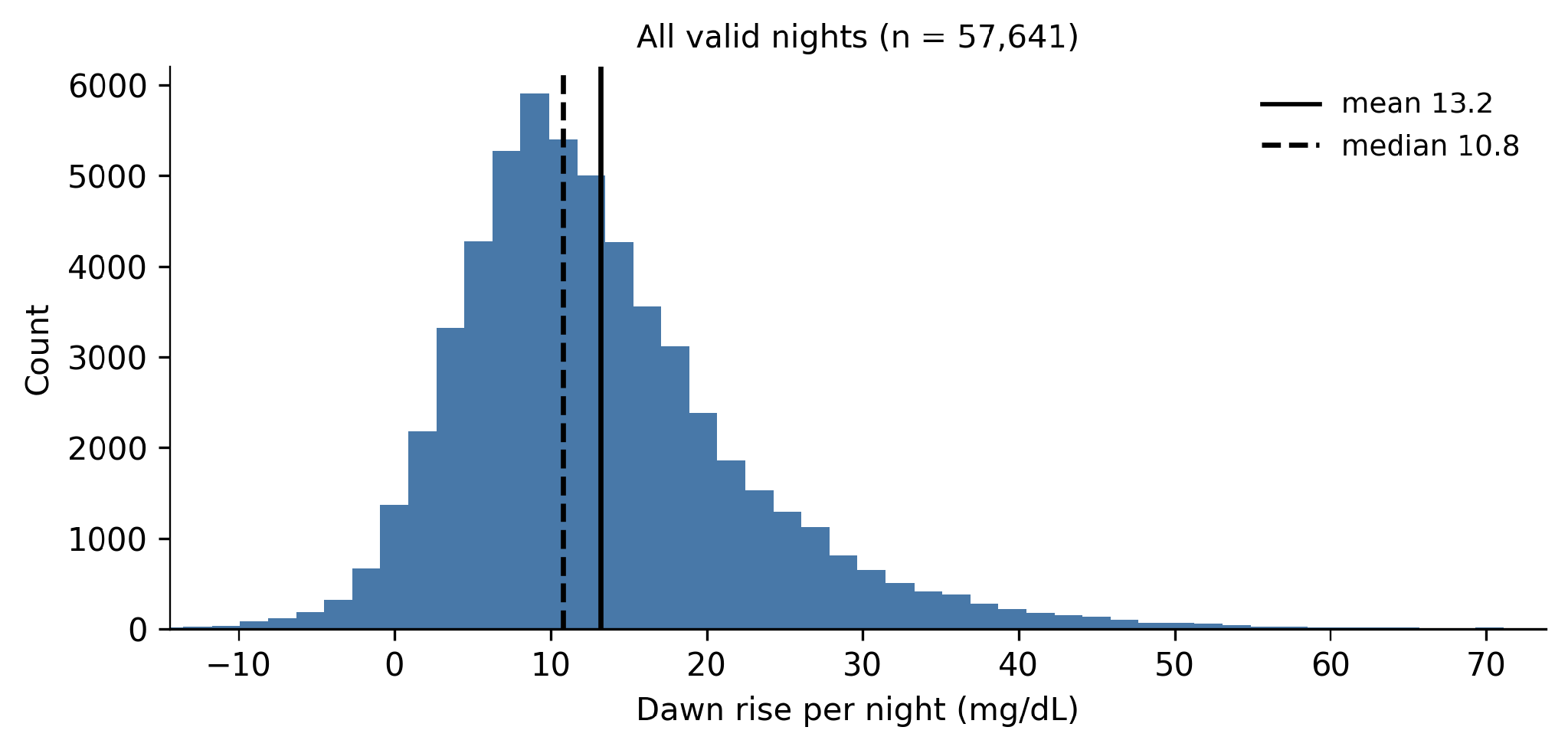

Supplementary Figure S3. Night-level distribution of the dawn rise. Distribution across all 57,641 valid nights; the solid line marks the mean and the dashed line the median. Bin edges are aligned to the 0.1 mmol/L (about 1.8 mg/dL) grid on which the CGM stores glucose, since the dawn rise is a difference of two such readings.

Supplementary Table S1. Robustness of the results to the three main analytic choices. (a) Sensitivity to the dawn-rise threshold used to classify DP-positive participants. (b) Sensitivity to the minimum number of valid nights required per participant. (c) Sensitivity to whether mornings suggestive of an unlogged early meal are excluded. The primary analysis is indicated in each panel.

**(a) Dawn-rise threshold (participants with at least five valid nights, n = 6,196)**

| **DP threshold (mg/dL)** | **DP+ (n)** | **DP+ prevalence** | **Split-half agreement** | **Cohen's kappa** | **FDR-significant DP+/DP- associations** |
| --- | --- | --- | --- | --- | --- |
| 10 | 4,367 | 70.5% | 67.8% | 0.299 | 25 / 41 |
| 15 | 2,037 | 32.9% | 67.7% | 0.290 | 22 / 41 |
| 20 (primary) | 708 | 11.4% | 81.6% | 0.214 | 20 / 41 |
| 25 | 216 | 3.5% | 88.2% | 0.160 | 17 / 41 |
| 30 | 71 | 1.1% | 95.3% | 0.152 | 17 / 41 |

**(b) Minimum valid nights per participant (dawn-rise threshold 20 mg/dL)**

| **Minimum nights** | **Participants** | **DP+ prevalence** | **Between-person SD (mg/dL)** | **Within-person mean SD (mg/dL)** | **FDR-significant correlations** |
| --- | --- | --- | --- | --- | --- |
| 3 | 7,440 | 12.2% | 6.0 | 7.8 | 30 / 41 |
| 5 (primary) | 6,196 | 11.4% | 5.8 | 7.8 | 29 / 41 |

**(c) Exclusion of mornings suggestive of an unlogged early meal (dawn-rise threshold 20 mg/dL, at least five valid nights)**

| Meal-based night exclusion | Valid nights | Participants (≥ 5 nights) | Mean dawn rise (mg/dL) | DP+ prevalence | Mean dawn rise of excluded nights |
| --- | --- | --- | --- | --- | --- |
| None (primary) | 57,641 | 6,196 | 13.2 | 11.4% | — |
| Mornings with a meal-shaped rise excluded | 57,057 | 6,154 | 13.0 | 10.3% | 35.3 |
| All mornings with a large pre-meal rise excluded | 52,351 | 5,722 | 12.2 | 6.7% | 23.3 |

Split-half agreement and Cohen’s kappa refer to the per-night DP classifier (a participant counts as DP-positive when at least half of their nights reach the threshold) applied to two temporal halves of each participant’s record; they are therefore not directly comparable with the N-night versus full-record agreement shown in Figure 2C. Raw agreement rises at strict thresholds because DP-positive becomes rare, so both halves almost always agree on the common DP-negative label, while chance-corrected agreement (kappa) does not improve. Counts of FDR-significant associations are out of the 41 clinical, CGM and dietary metrics tested. In panel (c) the acceleration/shape criterion targets meal-shaped spikes, whereas excluding every night with a large pre-meal rise also removes genuine steep dawn rises and is therefore confounded with the outcome, so its prevalence is a lower bound.
